# MultiPGS Prediction of Bipolar Disorder Diagnosis and Clinically Relevant Subphenotypes

**DOI:** 10.64898/2026.12.18.26370775

**Authors:** Brandon J. Coombes, Vanessa K. Pazdernik, Anthony Batzler, Bilge N. Ozdemir, Ada Man-Choi Ho, Balwinder Singh, Alfredo Cuellar-Barboza, Susan L. McElroy, Mark A. Frye, Joanna M. Biernacka

## Abstract

**Importance:** Bipolar disorder (BD) is clinically heterogeneous, but no large genome-wide association studies exist for most of its clinical subphenotypes, limiting genetic prediction of illness features that shape course and treatment.

**Objective:** To evaluate whether multi-polygenic score (PGS) models improve prediction of BD diagnosis and of clinically relevant BD subphenotypes.

**Design, Setting, and Participants:** This study used two cohorts of European-like ancestry. For BD diagnosis, 1796 cases from the Mayo Clinic Bipolar Disorder Biobank (MCBDB) were compared with 39,580 Mayo Clinic Biobank controls, split 80:20 into training and test sets. For subphenotypes, models were trained in 1789 MCBDB cases and externally validated in 994 cases with BD type I from GAIN-BD.

**Exposures:** LASSO models combining 52 psychiatric-curated PGS or these plus 490 PGS Catalog scores from a broad range of traits.

**Main Outcomes and Measures:** BD case-control status and 6 subphenotypes (bipolar type, early onset, rapid cycling, manic psychosis, suicide attempt, and alcohol use disorder [AUD]). Discrimination was measured by area under the curve (AUC) and effect sizes by OR per SD of score.

**Results:** For predicting BD at the more parsimonious penalty, both multi-PGS models retained the same 5 psychiatric PGS and outperformed the BD-PGS alone in the test set (AUC, 0.690 and 0.688 vs 0.647). Adding broad PGS scores did not improve on the psychiatric-curated panel. In MCBDB cases, only the psychiatric-curated model improved discrimination beyond covariates, for bipolar type, manic psychosis, and AUD (optimism-corrected AUC, 0.582-0.631 vs 0.522-0.563). In the validation GAIN-BD data, improvements over covariates were small but nominally significant for rapid cycling (AUC, 0.574 vs 0.521; p=0.023) and suicide attempt (0.569 vs 0.520; p=0.028) with the psychiatric-curated model and for AUD with the combined model (0.615 vs 0.573; p=0.046).

**Conclusions and Relevance:** The curated psychiatric PGS panel substantially improved prediction of BD over the BD-PGS alone, which may help identify individuals at high risk. For BD subphenotypes, the psychiatric-curated model captured modest signal beyond covariates, with limited replication in an independent cohort. Although not yet ready for individual prediction, multi-PGS models may, with larger and more diverse training samples, help inform illness course and comorbidity.

## Introduction

Bipolar disorder (BD) is a highly heritable (∼70-80%) and highly polygenic psychiatric illness marked by substantial clinical heterogeneity in illness course, comorbidity, and outcome.^1^ Despite large discovery genome-wide association studies (GWAS), polygenic scores (PGS) derived from the latest multi-ancestry meta-analyses for BD explain only a modest fraction of liability-scale variance, with a median AUC of approximately 0.70 for case-control discrimination.^2,3^ Even at this modest level, PGS-based case-control prediction is potentially clinically meaningful, with proposed uses including earlier identification of high-risk individuals, informing family counseling, and stratifying research cohorts, though clinical translation remains actively debated.^4^

Recently, combining many PGS into a multi-PGS via penalized regression has been shown to substantially improve prediction over a single-disorder PGS. Albiñana and colleagues ^5^ built a library of over 900 PGS and trained multi-PGS models for six major psychiatric disorders, finding a four- to nine-fold average increase in variance explained over a single-disorder PGS. The multi-PGS model for BD, however, showed comparatively modest improvement in prediction over the single BD-PGS while retaining only 10 non-zero PGS (compared with over 100 for ADHD and autism). Notably, Albiñana et al. explicitly recognized that this framework should extend beyond case-control diagnosis to disease subphenotypes, and may be especially beneficial in that context because well-powered GWAS and therefore PGS do not typically exist for subphenotypes; however they did not explore this application in their own work.

Before penalized-regression multi-PGS methods were developed, our group showed that BD subphenotypes have distinct, only partially overlapping polygenic architectures but any one PGS explained less than 2% of variance.^6^ However, a searching for a best-fit PGS across many PGS is limiting as a prediction strategy compared with a multi-PGS model, which can draw on hundreds of PGS simultaneously. Heterogeneity is a defining feature of BD, with subphenotypes differing in illness course and, in some cases, treatment response^7^. Genetic signal that tracks these distinctions could eventually help guide more individualized management, an outcome unlikely to come from case-control PGS alone. Validated multi-PGS models for BD subphenotypes would fill a crucial gap in genetic prediction.^5^

Here, we extend our prior work to consider multi-PGS models for BD subphenotypes. We first benchmark the multi-PGS approach using BD case-control status, testing whether a multi-PGS outperforms the single BD-PGS and comparing our results directly to Albiñana et al.,^5^ whose multi-PGS models showed modest gains for BD. We then turn to BD subphenotypes, where no subphenotype-specific GWAS or PGS yet exists, making multi-PGS potentially the only currently viable approach to genetic prediction. In this setting, the natural comparator is not a matched single PGS but the single most strongly associated PGS identified empirically from a marginal scan. Because that PGS is selected from among hundreds of candidates, it carries its own winner’s-curse risk.^8^ To address this, we validate externally in GAIN-BD, which was used as an independent cohort in our prior PGS study of BD subphenotypes, after association testing in the Mayo Clinic Bipolar Disorder Biobank (MCBDB).^6^ Together, these analyses test not only whether multi-PGS can outperform a single PGS for prediction of BD and its subphenotypes, but also whether any such advantage is robust enough to support its use as a genetic prediction tool for BD subphenotypes.

## Methods

### Study Cohorts and Phenotypes

The **MCBDB** recruited across multiple sites and enrolled adults diagnosed with bipolar disorder type I (BD-I), type II (BD-II), or schizoaffective (SZA) disorder bipolar type, confirmed via the Structured Clinical Interview for DSM-IV-TR (SCID), with subphenotypes ascertained through a clinical questionnaire and reviewing available electronic health records.^6,9^ Controls without a BD diagnosis were selected from the Mayo Clinic Biobank (MCB; N∼57K).^10^

For validation of subphenotype predictive models, we used data from the Bipolar Disorder Genome Study Consortium’s contribution to the Genetic Association Information Network (**GAIN-BD**),^11^ obtained via dbGaP (phs000017.v3.p1). All cases met DSM-IV criteria for BD type I and subphenotypes were ascertained via the Diagnostic Interview for Genetic Studies (DIGS).

Six BD subphenotypes were assessed. **Bipolar type** contrasted BD-I or SZA with BD-II. **Rapid cycling** was defined as four or more mood episodes in a year versus fewer. **Manic psychosis** was defined as presence versus absence of psychotic features during mania. **Early onset** was defined as age at onset ≤19 versus >19 years. **Suicide attempt** captured history of at least one suicide attempt versus none. Alcohol use disorder (**AUD**) captured comorbid lifetime AUD diagnosis. This study was approved by the Mayo Clinic Institutional Review Board (IRB 22-007202).

### Genotyping

Genotyping of MCBDB/MCB participants was performed in three batches: Genotyping-by-Sequencing (GxS) via the Regeneron Genetics Center for Mayo Clinic-recruited MCBDB subjects as well as controls from MCB, and the Illumina HumanOmniExpress 12v1 and Infinium Global Screening Array 24v2 for MCBDB participants recruited at other sites. Standard quality control (QC), TOPMed imputation,^12^ relatedness filtering (KING^13^), and ancestry estimation (ADMIXTURE^14^, principal components via FlashPCA2^15^) were performed as previously described.^16–18^

GAIN-BD genotyping was performed using Affymetrix Genome-Wide Human SNP Array 6.0 and QC, imputation, relatedness, and ancestry estimation were performed using the identical pipeline described above for the MCBDB/MCB.

We restricted both samples to unrelated individuals of European-like ancestry for all analyses out of caution given known reduced PGS portability across ancestries.^19^ Restricting to an ancestrally homogeneous sample removes this confound, so differences between multi-PGS and single-PGS models better reflect prediction rather than ancestry handling. After genotyping QC and this restriction, the MCBDB and GAIN-BD included 1,789 and 994 cases, respectively as well as 41,376 MCB controls.

### PGS Construction

We constructed two nested sets of polygenic scores to build multi-PGS models. The psychiatric-curated panel comprised 52 PGS selected *a* priori for established or hypothesized relevance to BD and its clinical course (**eTable 1**). These included psychiatric and substance use disorders, behavioral and personality traits (e.g., neuroticism, risk tolerance, educational attainment), sleep and circadian traits, antidepressant response, and somatic traits and biomarkers linked to psychiatric comorbidity (eg, body mass index, C-reactive protein, liver enzymes). PGS estimated using PRS-CS-auto^20^ with the HapMap3 European LD reference panel in the imputed genotype data of both the MCBDB/MCB and GAIN-BD.

An additional set of PGS was selected from the PGS Catalog.^21^ From the more than 3,000 scores available in the Catalog at the time of curation, we excluded redundant scores and favored phenotypically distinct traits, yielding 514 PGS (**eTable 2**). A PLINK-based weighted scoring approach^22^ applied each score’s published per-variant weights directly to our imputed genotypes.

After randomly removing one member of each highly correlated pair (r>0.9), the combined pool comprised 542 PGS (52 psychiatric-curated and 490 PGS Catalog scores). All PGS were standardized to mean 0 and SD 1 prior to analysis, among all participants in Stage 1 and GAIN-BD in Stage 2.

### Statistical Analysis

Our two-stage analytic workflow is summarized in **eFigure 1**. At each stage, we compared two multi-PGS models built from the panels described above: Model A, a psychiatric-curated model using only the 52 curated PGS, and Model B, a combined model adding the 490 PGS Catalog scores for a total of 542 PGS. Comparing them lets us ask whether the advantage of a multi-PGS approach depends on scanning the broader, phenotypically agnostic PGS Catalog or is already captured by a much smaller, purpose-built psychiatric panel. These models are also compared to a single PGS to show the advantage of using multiple PGS in prediction. Stage 1 applied this comparison to BD case-control status, where a disorder-matched PGS (BD-PGS) provides the benchmark. Stage 2 applied it to BD subphenotypes, where no matched PGS exists and the benchmark was instead identified empirically.

#### Stage 1: BD Case-Control Analysis

Multi-PGS models were fit via LASSO-penalized logistic regression (R package glmnet) in the sample of MCBDB cases and MCB controls (European ancestry, N=41,376), randomly split into an 80% training sample and a 20% held-out test sample stratified by case status. In the training sample, standardized PGS were entered together with the first ten principal components (PCs) of ancestry, which were included as unpenalized covariates. Models were retained at two values of the penalty parameter selected to minimize 10-fold cross-validated deviance (*λ*_*min*_) and the largest value within one standard error of that minimum (*λ*_1*se*_). We report *λ*_1*se*_ as the primary model and *λ*_*min*_ for comparison. For each model, a multi-PGS score was computed as the LASSO-weighted sum of the selected PGS, standardized to mean 0 and SD 1 in the training sample, and entered with the PCs into a logistic regression to predict BD status. The BD-PGS served as the single-PGS comparator, alongside a covariate-only null model.

Because the training sample was used for both variable selection and estimation, training AUCs were corrected for optimism using Harrell’s bootstrap (500 resamples, stratified by outcome status), with PGS standardization, cross-validated penalty selection and model fitting repeated within each resample. For external validation, PGS standardization parameters, LASSO weights and the mean and standard deviation of the multi-PGS score were taken from the training sample and applied unchanged to the held-out test sample; the multi-PGS and PC coefficients were then re-estimated by logistic regression in the test sample. AUCs were compared using DeLong’s test.^23^

#### Stage 2: BD Subphenotype Analysis

We first performed a marginal scan testing the association of each PGS with each subphenotype in the MCBDB, adjusting for PC1 and genotype batch. Because no well-powered GWAS exists for the specific subphenotypes, the PGS with the strongest association in the marginal scan (i.e., smallest p-value) served as the single-PGS benchmark comparator. We then fit Models A and B via LASSO as in Stage 1, with PC1 and genotype batch as unpenalized covariates. Because *λ*_1*se*_ retained no PGS for most subphenotypes (eTable 3), Stage 2 models used *λ*_*min*_. Optimism-corrected AUCs for both multi-PGS models, the single-PGS comparator, and the covariate-only model were obtained using Harrell’s bootstrap (500 resamples), with the marginal scan, PGS standardization, cross-validated penalty selection and model fitting repeated within each resample, so that the comparator’s corrected AUC accounts for winner’s curse.

The trained models were then evaluated in GAIN-BD for the subphenotypes available in that cohort. The trained LASSO weights and the selected single PGS were taken from the training sample (MCBDB) without reselection. We then computed the multi-PGS score from these trained weights in GAIN-BD, then fit logistic regression models of each subphenotype on that score, or on the selected single PGS, together with covariates. AUCs and ORs were estimated from these models. Because GAIN-BD played no part in PGS selection or weighting, this comparison is not affected by the winner’s curse. AUCs were compared using DeLong’s test. Optimism-corrected AUCs were compared using the bootstrap distribution of their differences.

For both stages, effect sizes were evaluated as the OR per SD increase in the score and as the OR comparing individuals in the top decile of the score with the remaining 90%. Stage 1 effect sizes were estimated in the test set, and Stage 2 effect sizes were estimated in GAIN-BD. All tests were two-sided, with p<0.05 considered nominally significant. Analyses were performed using R 4.4.1.

## Results

### Cohort Characteristics

The Stage 1 case-control analysis included 41,376 European-like ancestry participants (train n=33,100, test n=8,276): 1,796 BD cases from the MCBDB and 39,580 controls from the MCB. The Stage 2 subphenotype analysis included 1,789 MCBDB cases with subphenotype data, with external validation in 994 GAIN-BD cases (**Table 1**). Because GAIN-BD is exclusively BD-I, it shows a markedly different subphenotype profile than the MCBDB: manic psychosis is more than twice as prevalent in GAIN-BD (65% vs. 30.4%), and suicide attempt (44% vs. 33.3%) and alcohol use disorder (46% vs. 41.8%) were also more common.

**Table 1.**
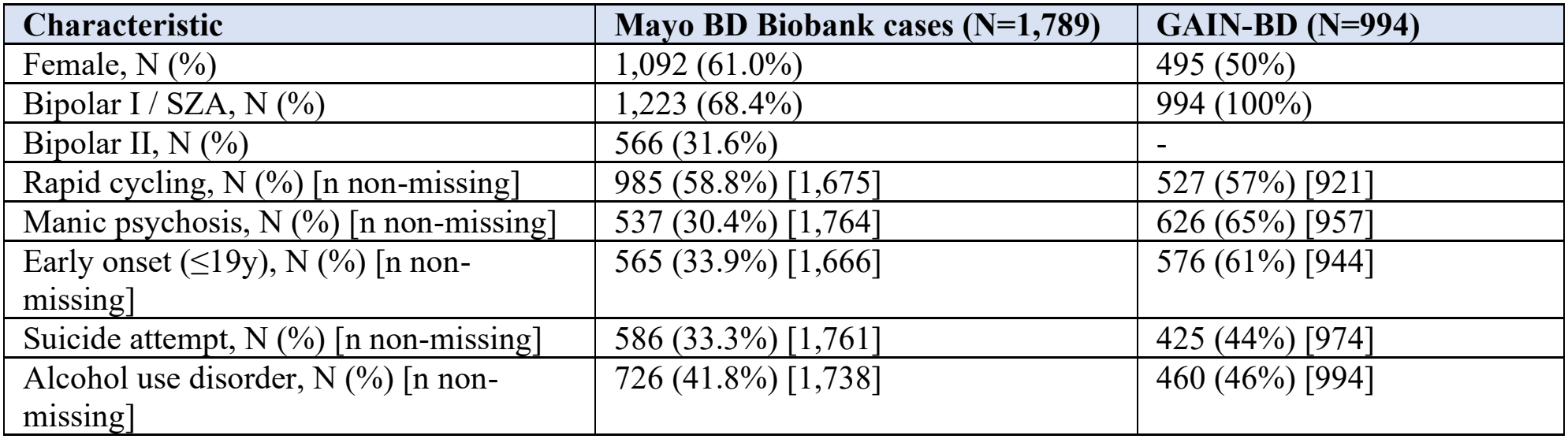
Stage 2 sample characteristics of cases from each cohort. GAIN-BD is 100% BD-I recruited (no BD-II comparison group).

#### Stage 1: Cases vs. Controls

Stage 1 tested whether a multi-PGS model, built from either the psychiatric-curated panel or the combined panel adding broader PGS Catalog scores, outperforms the single BD-PGS for BD case-control discrimination. At *λ*_1 *se*_, both models retained the same 5 psychiatric PGS (BD, suicide attempt, schizophrenia, major depression, and problematic alcohol use) and no PGS Catalog scores (**Figure 1**). At *λ*_*min*_, the psychiatric-curated model retained 29 PGS and the combined model retained 29 and 40 PGS (11 psychiatric-curated and 29 PGS Catalog). Psychiatric-curated and combined models achieved nearly identical test-set AUCs at both penalties (*λ*_*min*_: 0.693 for both; *λ*_1*se*_: 0.690 and 0.688, respectively), and all four exceeded the AUC of the BD-PGS alone (0.647; all p<0.001). The *λ*_1 *se*_ models showed less optimism in training than at *λ*_*min*_ for both the psychiatric-curated model (0.004 vs 0.011) and the combined model (0.013 vs 0.055; eTable 3). Per SD increase in score, the *λ*_1 *se*_ psychiatric-curated and combined models showed larger odds ratios (OR=1.84 [95% CI, 1.65-2.06] and OR=1.83 [95% CI, 1.64-2.04]) than BD-PGS alone (OR=1.52 [95% CI, 1.36-1.70]; Figure 2A), with the same pattern in the top decile (OR=2.54 [95% CI, 1.95-3.28] and OR=2.55 [95% CI, 1.96-3.29] vs OR=1.86 [95% CI, 1.39-2.46]; **Figure 2B**).

**Figure 1.**
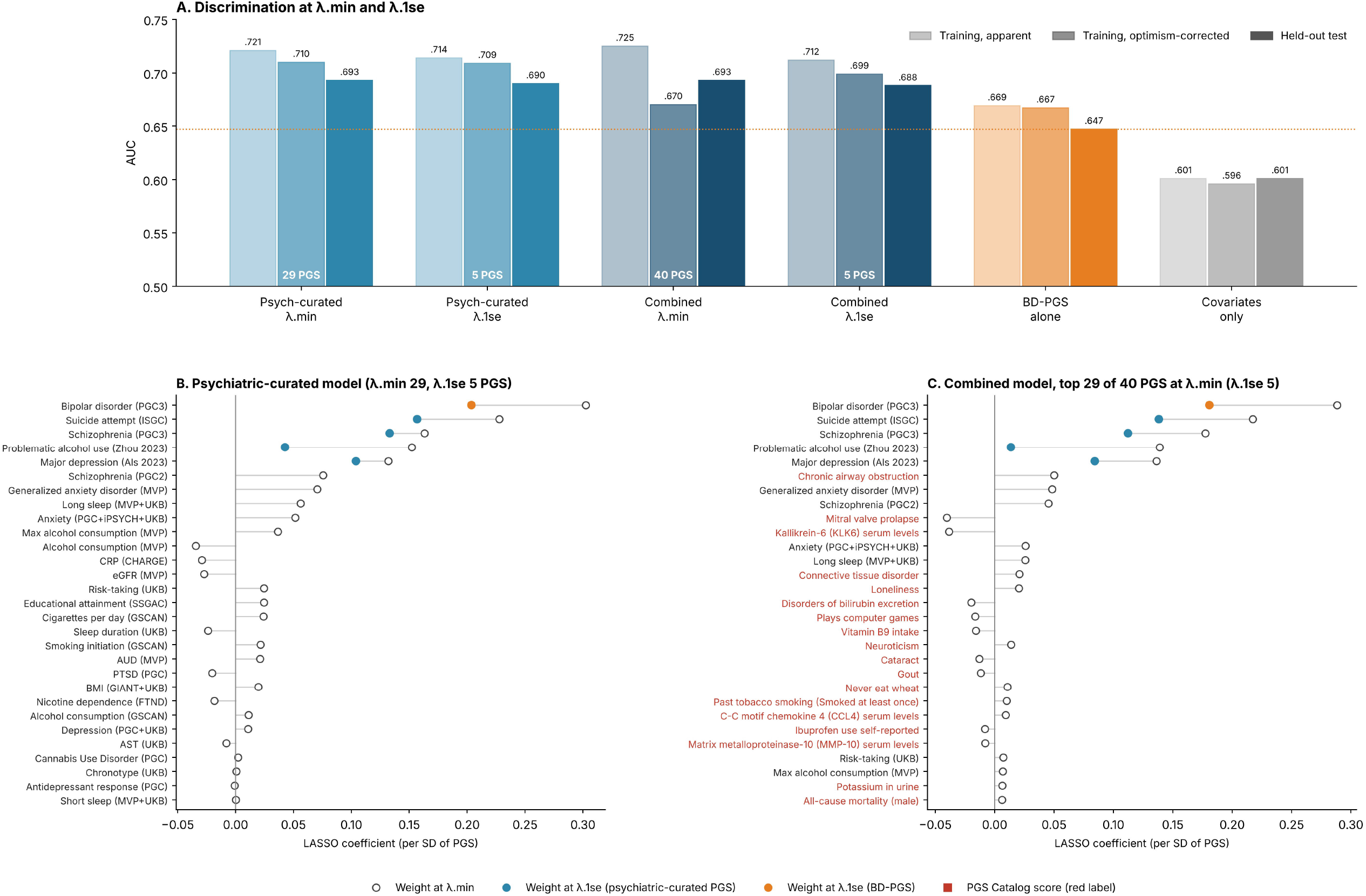
Stage 1 multi-PGS models for BD case-control status at two LASSO penalties. **(A)** Area under the curve (AUC) in the training sample (apparent and optimism-corrected) and in the held-out test sample for the psychiatric-curated (Model A) and combined (Model B) models at λ.min and λ.1se, the BD-PGS alone and the covariate-only model. Optimism-corrected AUCs are from Harrell’s bootstrap (500 resamples). Numbers at the base of the bars give the PGS retained, and the dotted line marks the test AUC of the BD-PGS alone. **(B)** LASSO coefficients of the PGS retained by the psychiatric-curated model at λ.min (open circles) and λ.1se (filled circles). **(C)** Same as B for the combined model, showing the 29 largest of 40 PGS retained at λ.min; PGS Catalog scores are labeled in red. Models were fit in the training sample (N=33,100) with PC1 to PC10 as unpenalized covariates.

**Figure 2.**
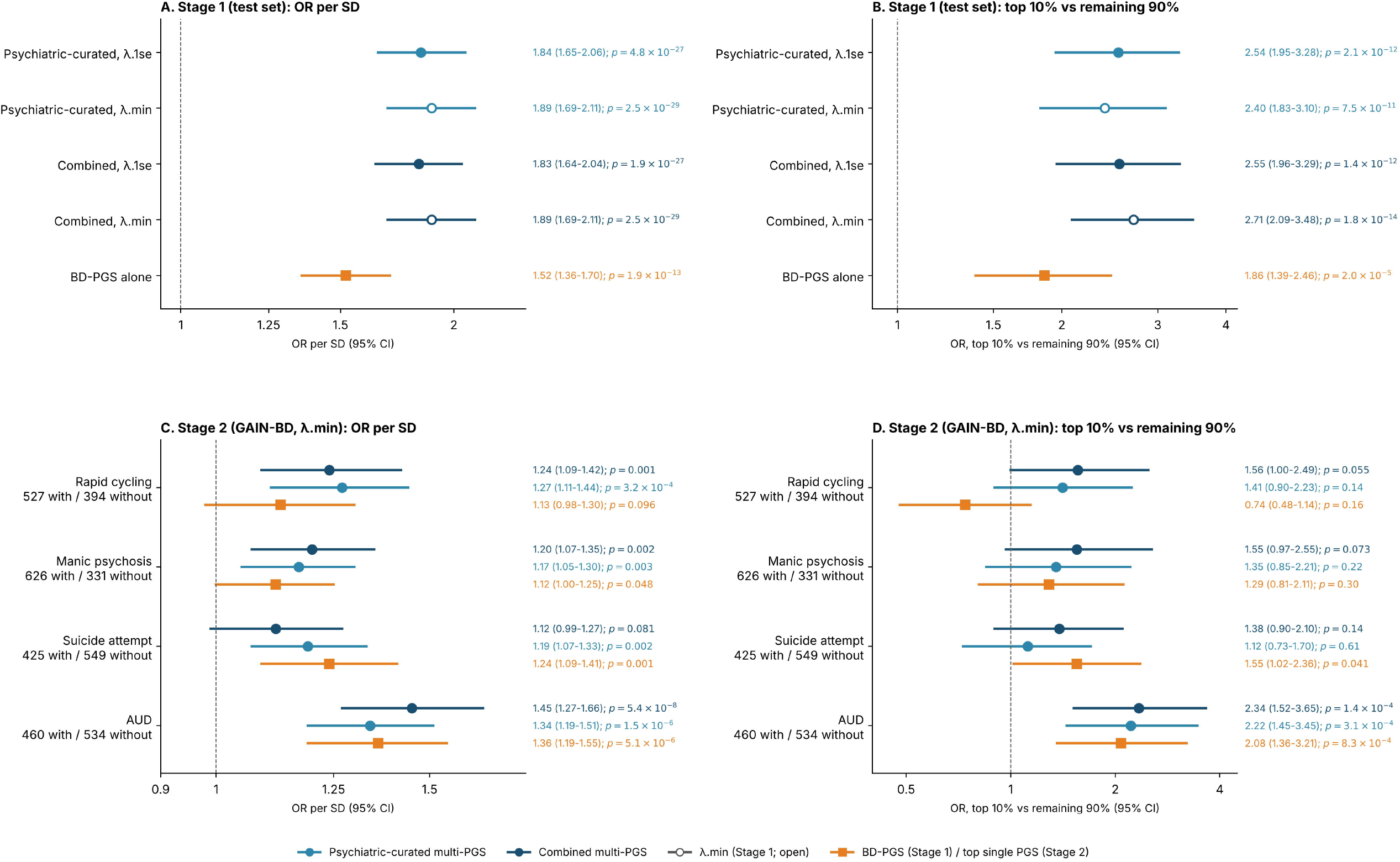
Effect sizes of the multi-PGS models for BD and clinically relevant subphenotypes. **(A)** Stage 1, odds ratio (OR) for BD per 1-SD increase in score in the held-out test set (383 cases, 7,893 controls), for each multi-PGS model at λ.1se (filled) and λ.min (open) and for the BD-PGS alone. **(B)** Stage 1, OR comparing the top 10% of each score with the remaining 90%. **(C)** Stage 2, OR per 1-SD increase in score for each subphenotype in GAIN-BD, for the combined and psychiatric-curated models (λ.min) and the top single PGS. **(D)** Stage 2, OR comparing the top 10% of each score with the remaining 90% in GAIN-BD. In C and D, sample sizes are individuals with and without each feature. Points show ORs and horizontal lines 95% CIs. The x axes are on a logarithmic scale, and the dashed vertical line marks OR=1. Scores were standardized within each analysis sample (all participants in Stage 1, cases only in Stage 2).

#### Stage 2: Subphenotypes

For each subphenotype, a marginal scan of the 542 PGS in the MCBDB identified a single-PGS comparator: BD-PGS for bipolar type and manic psychosis, age at alcohol initiation for rapid cycling, age at first sexual intercourse for suicide attempt, smoking initiation for AUD, and skin tanning for early onset. We then trained multi-PGS models (**eFigures 2-7**) for each of the six subphenotypes in the MCBDB. At *λ*_*min*_, the combined model retained between 4 and 30 PGS for five subphenotypes (30 for manic psychosis, 25 for AUD, 23 for bipolar type, 17 for suicide attempt, and 4 for rapid cycling) and none for early onset. The psychiatric-curated model retained 6 to 32 PGS. The two models often prioritized the same PGS. For bipolar type, BD-PGS had the largest weight, and for manic psychosis, BD-PGS and schizophrenia-PGS were the two largest. For rapid cycling and AUD, the top PGS in both models were using GWAS of ages of alcohol initiation and smoking initiation, respectively. For suicide attempt, the models diverged: age at first sexual intercourse was the top PGS in the combined model but was generalized epilepsy and antidepressant response PGSs in the psychiatric-curated panel.

The top single PGS improved on covariates only for AUD (0.596 vs 0.537, p=0.010), and neither multi-PGS model significantly outperformed it. After optimism correction, the combined model did not improve on covariates for any subphenotype (AUC 0.488-0.537) in the training data, reflecting large optimism (0.145-0.159; **eTable 3**). The psychiatric-curated model showed less optimism (0.040-0.050) and improved on covariates for bipolar type (0.629 vs 0.563, p=0.005), manic psychosis (0.582 vs 0.522, p=0.018), and AUD (0.631 vs 0.537, p<0.001), but not for rapid cycling, suicide attempt, or early onset (**Figure 3A**).

**Figure 3.**
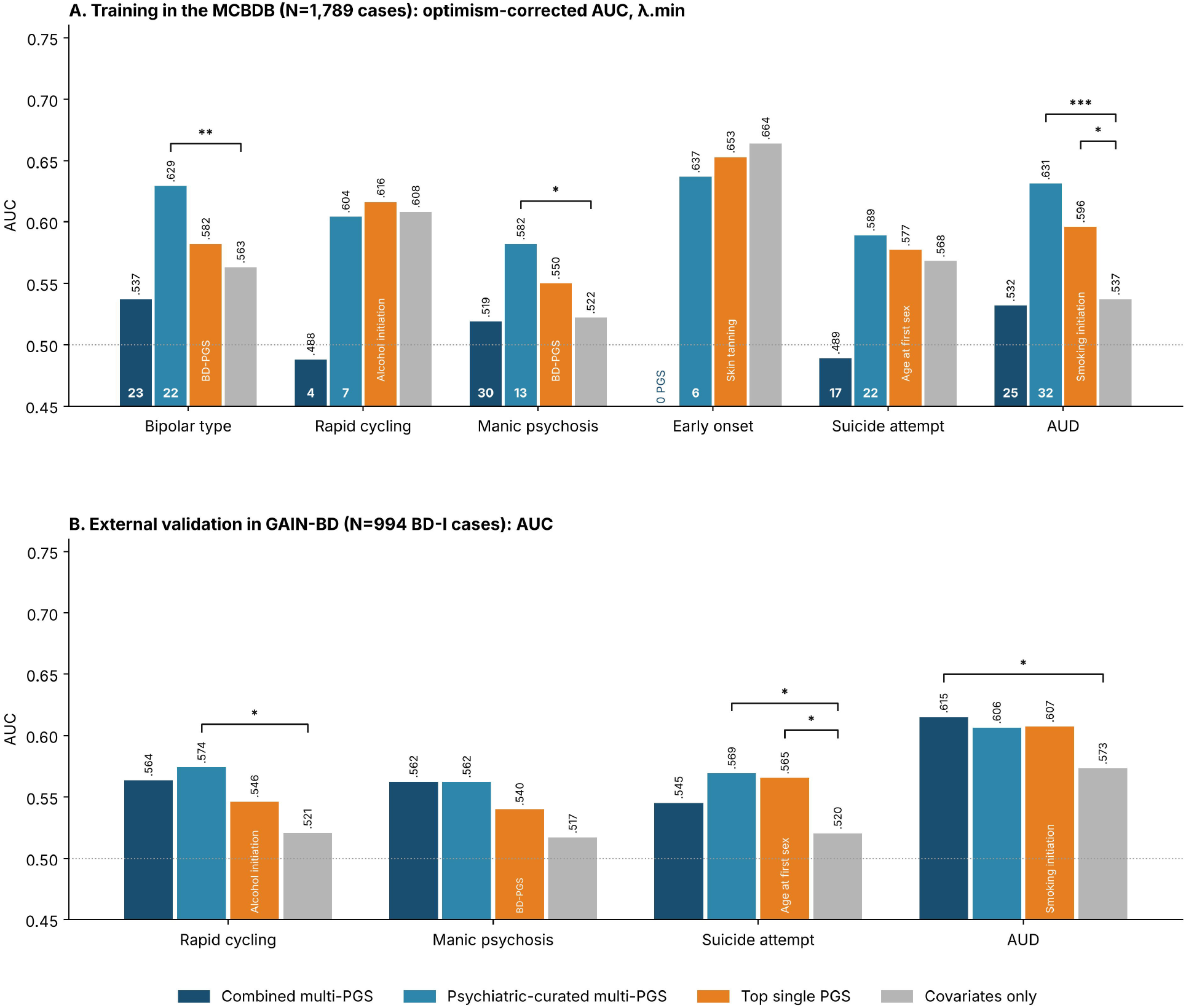
Discrimination of the multi-PGS models and the top single PGS for BD subphenotypes. **(A)** Optimism-corrected AUC in the MCBDB (N=1,789 cases) at λ.min, from Harrell’s bootstrap (500 resamples), with the marginal scan, PGS standardization, penalty selection and model fitting repeated in each resample. Numbers at the base of the bars give the PGS retained, and the label in each orange bar names the top single PGS. For early onset, the combined model retained no PGS. **(B)** AUC in GAIN-BD (N=994 BD-I cases) for the 4 subphenotypes available. Brackets connect each model to the covariate-only model when its AUC is significantly higher (* p<0.05, ** p<0.01, *** p<0.001; bootstrap test of optimism-corrected AUCs in A, DeLong test in B).

We next tested trained models in the GAIN-BD cohort for rapid cycling, manic psychosis, suicide attempt, and AUD (**Figure 3B**). Bipolar type could not be tested in GAIN-BD as only BD-I cases were recruited, and early onset was not tested because no model improved on covariates in the MCBDB. Discrimination was modest (AUC 0.545-0.615 for the combined model, 0.562-0.606 for the psychiatric-curated model, and 0.540-0.607 for the top single PGS). Improvement over covariates was nominally significant for rapid cycling (0.574 vs 0.521, p=0.023) and suicide attempt (0.569 vs 0.520, p=0.028) with the psychiatric-curated model, and for AUD with the combined model (0.615 vs 0.573, p=0.046). However, neither multi-PGS model significantly outperformed the top single PGS (**Figure 3B**). Effect sizes per SD of score were more consistent than the AUC gains (**Figure 2C**). The psychiatric-curated multi-PGS was associated with all four subphenotypes (OR 1.17-1.34, all p≤0.003), and the combined multi-PGS with all except suicide attempt (OR 1.20-1.45), with the largest effects for AUD (combined OR=1.45 [95% CI, 1.27-1.66]; psychiatric-curated OR=1.34 [95% CI, 1.19-1.51]).

## Discussion

In this study, we evaluated whether multi-PGS derived either from psychiatric-curated PGS or from a broader panel of PGS improve genetic prediction of BD and of clinically relevant BD subphenotypes. We first benchmarked the approach on BD case-control status, where both multi-PGS models outperformed the BD-PGS in a held-out test set. This advantage was driven by the psychiatric-curated panel, as adding PGS Catalog scores did not further improve discrimination. We then applied the same framework to six BD subphenotypes. In the MCBDB, only the psychiatric-curated model improved discrimination beyond covariates, for bipolar type, manic psychosis, and AUD. In external validation in GAIN-BD, gains in discrimination were small, but per-SD associations were consistently positive, most clearly for AUD.

Our case-control results contrast with those of Albiñana and colleagues,^5^ who showed modest gains for BD compared to other psychiatric disorders when moving from a single BD-PGS to a multi-PGS. In our data, both multi-PGS models improved substantially on the BD-PGS. This difference may reflect our curated psychiatric panel, differences in case ascertainment, or the different metrics used to quantify improvement. Beyond the BD-PGS itself, psychiatric traits genetically correlated with BD had the largest weights, including suicide attempt, schizophrenia, major depression, and problematic alcohol use, while adding several hundred PGS Catalog scores did not improve discrimination. At the more parsimonious *λ*_1 *se*_, both models converged on the same five psychiatric PGS with no loss of test performance. Together, these results suggest that the benefit of a multi-PGS for BD comes mainly from capturing shared psychiatric liability rather than from the breadth of the PGS library.

Related-trait PGS are even more important for BD subphenotypes, for which no well-powered GWAS exist. Our earlier work in the same two cohorts found distinct PGS associations among 14 candidate PGS, although each PGS explained little variance.^6^ Here, we drew on a much larger PGS library, nearly doubled the MCBDB sample size, and moved from association testing to prediction by training models in the MCBDB and validating them in GAIN-BD. Several findings converged with this earlier work. For manic psychosis, the BD-PGS and schizophrenia-PGS received the largest weights in both models, consistent with the previously reported association between schizophrenia-PGS and psychosis in BD.^6,24^ For rapid cycling, suicide attempt, and AUD, the top-weighted PGS in the combined model reflected externalizing and substance use traits (ages at alcohol initiation, first sexual intercourse, and smoking initiation),^25^ broadly consistent with the earlier associations of rapid cycling with ADHD-PGS and of suicide attempt with lower educational attainment PGS.^6^

Convergence with prior work supports the plausibility of multi-PGS models. However, in GAIN-BD, prediction gains over covariates alone were small, although per-SD effect sizes were directionally consistent across subphenotypes. Several factors likely contribute. Although our MCBDB training sample was nearly twice as large as in our earlier work, it remains small for estimating weights across hundreds of correlated PGS. This was evident in the combined model, whose optimism of 0.15 removed any advantage over covariates. GAIN-BD also differs from the MCBDB in ways that may limit model transportability including recruitment of BD-I cases only. The psychiatric-curated model showed far less optimism, mirroring the case-control results and suggesting that a curated panel generalizes better when training data are limited. Penalty choice reinforced this point. In case-control analyses, *λ*_1*se*_ gave sparser models with equal test performance, but in subphenotype samples of under 2,000 cases it selected no PGS for most outcomes, forcing the use of *λ*_*min*_ and less parsimonious models. Assuming subphenotypes are heritable, just as single-trait PGS improved as discovery GWAS grew larger,^2,3^ multi-PGS models for BD subphenotypes should improve with larger training samples, for example through consortium efforts that harmonize subphenotype definitions across cohorts.^26^ Such efforts will also need to address ancestry. We restricted our analyses to individuals of European ancestry because most PGS are derived from GWAS of European-ancestry samples and transfer poorly to other ancestries,^19^ and combining many such scores may compound this limitation. Extending multi-PGS models beyond European-ancestry populations will require larger and more diverse samples. It will also require new methods that account for ancestry when combining many scores into a multi-PGS, as PRS-CSx^27^ does when constructing single PGS from multi-ancestry GWAS.

Sample overlap between PGS discovery GWAS and our target samples also cannot be fully excluded. GAIN-BD participants contributed to the BD discovery GWAS, and overlap with the many GWAS underlying PGS Catalog scores is difficult to determine. Because our subphenotype analyses were restricted to cases and the Catalog scores index other traits, such overlap is unlikely to materially affect our results. However, overlap will become harder to avoid as GWAS increasingly draw on the same large biobanks, and each additional score in a multi-PGS is another potential source.^28^ Routine reporting of contributing cohorts and methods that account for overlap across many scores will be needed as multi-PGS models are scaled up.

In this study, a multi-PGS model built from a curated panel of psychiatric PGS improved prediction of BD beyond the BD-PGS alone, and showed modest predictive value for BD subphenotypes, most consistently for the psychiatric-curated panel. At their current level of performance, these models are better suited to stratifying research cohorts than to individual clinical prediction. Larger training samples, harmonized subphenotype definitions, and methods that extend across ancestries will be needed to determine whether multi-PGS models can contribute to more individualized care in BD.

## Data Availability

All data produced in the present study are available upon reasonable request to the authors. GAIN-BD data is available on dbGaP through dbGaP accession number phs000017.v3.p1.

## Acknowledgements

The Mayo Clinic Bipolar Disorder Biobank was supported by the Marriott Foundation. This study was supported by the Thomas and Elizabeth Grainger Fund in Bipolar Functional Genomics and Drug Development and by National Institute of Mental Health (NIMH) grant R01MH137213 (PI: Biernacka). The Mayo Clinic Biobank and Project Generation were supported in part by the Mayo Clinic Center for Individualized Medicine. We acknowledge the Regeneron Genetics Center for providing the genetic data for Mayo Clinic Biobank participants and a subset of participants in the Mayo Clinic Bipolar Disorder Biobank. We also acknowledge the Mayo Clinic Biobank and Mayo Clinic Bipolar Disorder Biobank research teams, as well as the patient-participants who consented to participate in these research programs.

Funding support for the Whole Genome Association Study of Bipolar Disorder was provided by the National Institute of Mental Health (NIMH) and the genotyping of samples was provided through the Genetic Association Information Network (GAIN). The datasets used for the analyses described in this manuscript were obtained from the database of Genotypes and Phenotypes (dbGaP) found at http://www.ncbi.nlm.nih.gov/gap through dbGaP accession number phs000017.v3.p1 (project #36241). Samples and associated phenotype data for the Collaborative Genomic Study of Bipolar Disorder were provided by the NIMH Genetics Initiative for Bipolar Disorder. Data and biomaterials were collected in four projects that participated in NIMH Bipolar Disorder Genetics Initiative. From 1991-98, the Principal Investigators and Co-Investigators were: Indiana University, Indianapolis, IN, U01 MH46282, John Nurnberger, M.D., Ph.D., Marvin Miller, M.D., and Elizabeth Bowman, M.D.; Washington University, St. Louis, MO, U01 MH46280, Theodore Reich, M.D., Allison Goate, Ph.D., and John Rice, Ph.D.; Johns Hopkins University, Baltimore, MD, U01 MH46274, J. Raymond DePaulo, Jr., M.D., Sylvia Simpson, M.D., MPH, and Colin Stine, Ph.D.; NIMH Intramural Research Program, Clinical Neurogenetics Branch, Bethesda, MD, Elliot Gershon, M.D., Diane Kazuba, B.A., and Elizabeth Maxwell, M.S.W. Data and biomaterials were collected as part of ten projects that participated in the NIMH Bipolar Disorder Genetics Initiative. From 1999-03, the Principal Investigators and Co-Investigators were: Indiana University, Indianapolis, IN, R01 MH59545, John Nurnberger, M.D., Ph.D., Marvin J. Miller, M.D., Elizabeth S. Bowman, M.D., N. Leela Rau, M.D., P. Ryan Moe, M.D., Nalini Samavedy, M.D., Rif El-Mallakh, M.D. (at University of Louisville), Husseini Manji, M.D. (at Wayne State University), Debra A. Glitz, M.D. (at Wayne State University), Eric T. Meyer, M.S., Carrie Smiley, R.N., Tatiana Foroud, Ph.D., Leah Flury, M.S., Danielle M. Dick, Ph.D., Howard Edenberg, Ph.D.; Washington University, St. Louis, MO, R01 MH059534, John Rice, Ph.D., Theodore Reich, M.D., Allison Goate, Ph.D., Laura Bierut, M.D.; Johns Hopkins University, Baltimore, MD, R01 MH59533, Melvin McInnis, M.D., J. Raymond DePaulo, Jr., M.D., Dean F. MacKinnon, M.D., Francis M. Mondimore, M.D., James B. Potash, M.D., Peter P. Zandi, Ph.D., Dimitrios Avramopoulos, and Jennifer Payne; University of Pennsylvania, PA, R01 MH59553, Wade Berrettini, M.D., Ph.D.; University of California at Irvine, CA, R01 MH60068, William Byerley, M.D., and Mark Vawter, M.D.; University of Iowa, IA, R01 MH059548, William Coryell, M.D., and Raymond Crowe, M.D.; University of Chicago, IL, R01 MH59535, Elliot Gershon, M.D., Judith Badner, Ph.D., Francis McMahon, M.D., Chunyu Liu, Ph.D., Alan Sanders, M.D., Maria Caserta, Steven Dinwiddie, M.D., Tu Nguyen, Donna Harakal; University of California at San Diego, CA, R01 MH59567, John Kelsoe, M.D., Rebecca McKinney, B.A.; Rush University, IL, R01 MH059556, William Scheftner, M.D., Howard M. Kravitz, D.O., M.P.H., Diana Marta, B.S., Annette Vaughn-Brown, MSN, RN, and Laurie Bederow, MA; NIMH Intramural Research Program, Bethesda, MD, 1Z01MH002810-01, Francis J. McMahon, M.D., Layla Kassem, PsyD, Sevilla Detera-Wadleigh, Ph.D., Lisa Austin, Ph.D., Dennis L. Murphy, M.D.

## References

1. O’Connell KS, Coombes BJ. Genetic contributions to bipolar disorder: current status and future directions. Psychol Med. 2021;51(13):2156–2167.

2. O’Connell KS, Koromina M, van der Veen T, et al. Genomics yields biological and phenotypic insights into bipolar disorder. Nature. 2025;639(8056):968–975.

3. Mullins N, Forstner AJ, O’Connell KS, et al. Genome-wide association study of more than 40,000 bipolar disorder cases provides new insights into the underlying biology. Nat Genet. 2021;53(6):817–829.

4. Murray GK, Lin T, Austin J, McGrath JJ, Hickie IB, Wray NR. Could Polygenic Risk Scores Be Useful in Psychiatry?: A Review. JAMA Psychiatry. 2021;78(2):210–219.

5. Albiñana C, Zhu Z, Schork AJ, et al. Multi-PGS enhances polygenic prediction by combining 937 polygenic scores. Nat Commun. 2023;14(1):4702.

6. Coombes BJ, Markota M, Mann JJ, et al. Dissecting clinical heterogeneity of bipolar disorder using multiple polygenic risk scores. Transl Psychiatry. 2020;10(1):314.

7. Singh B, Ho AMC, Coombes BJ, et al. The anxious bipolar phenotype: clinical complexity and treatment response. Int J Bipolar Disord. 2026;14(1). doi:10.1186/s40345-026-00415-z

8. Palmer C, Pe’er I. Statistical correction of the Winner’s Curse explains replication variability in quantitative trait genome-wide association studies. PLoS Genet. 2017;13(7):e1006916.

9. Frye MA, McElroy SL, Fuentes M, et al. Development of a bipolar disorder biobank: differential phenotyping for subsequent biomarker analyses. Int J Bipolar Disord. 2015;3(1):30.

10. Olson JE, Ryu E, Johnson KJ, et al. The Mayo Clinic Biobank: a building block for individualized medicine. Mayo Clin Proc. 2013;88(9):952–962.

11. GAIN Collaborative Research Group, Manolio TA, Rodriguez LL, et al. New models of collaboration in genome-wide association studies: the Genetic Association Information Network. Nat Genet. 2007;39(9):1045–1051.

12. Das S, Forer L, Schönherr S, et al. Next-generation genotype imputation service and methods. Nat Genet. 2016;48(10):1284–1287.

13. Manichaikul A, Mychaleckyj JC, Rich SS, Daly K, Sale M, Chen WM. Robust relationship inference in genome-wide association studies. Bioinformatics. 2010;26(22):2867–2873.

14. Alexander DH, Novembre J, Lange K. Fast model-based estimation of ancestry in unrelated individuals. Genome Res. 2009;19(9):1655–1664.

15. Abraham G, Qiu Y, Inouye M. FlashPCA2: principal component analysis of Biobank-scale genotype datasets. Bioinformatics. 2017;33(17):2776–2778.

16. Ercis M, Coombes BJ, Melhuish Beaupre LM, et al. The Distinct Role of Family History and Polygenic Risk Scores of Psychiatric Disorders on Lithium Response in Bipolar Disorder. Bipolar Disorders. 2026;28(4):e70126.

17. Coombes BJ, Landi I, Choi KW, et al. The genetic contribution to the comorbidity of depression and anxiety: a multi-site electronic health records study of almost 178 000 people. Psychol Med. 2023;53(15):7368–7374.

18. Sanchez-Ruiz JA, Coombes BJ, Pazdernik VM, et al. Clinical and genetic contributions to medical comorbidity in bipolar disorder: a study using electronic health records-linked biobank data. Mol Psychiatry. 2024;29(9):2701–2713.

19. Martin AR, Kanai M, Kamatani Y, Okada Y, Neale BM, Daly MJ. Clinical use of current polygenic risk scores may exacerbate health disparities. Nat Genet. 2019;51(4):584–591.

20. Ge T, Chen CY, Ni Y, Feng YCA, Smoller JW. Polygenic prediction via Bayesian regression and continuous shrinkage priors. Nat Commun. 2019;10(1):1776.

21. Lambert SA, Gil L, Jupp S, et al. The Polygenic Score Catalog as an open database for reproducibility and systematic evaluation. Nat Genet. 2021;53(4):420–425.

22. Lambert SA, Wingfield B, Gibson JT, et al. The Polygenic Score Catalog: new functionality and tools to enable FAIR research. medRxiv. Published online May 31, 2024. doi:10.1101/2024.05.29.24307783

23. DeLong ER, DeLong DM, Clarke-Pearson DL. Comparing the areas under two or more correlated receiver operating characteristic curves: a nonparametric approach. Biometrics. 1988;44(3):837–845.

24. Markota M, Coombes BJ, Larrabee BR, et al. Association of schizophrenia polygenic risk score with manic and depressive psychosis in bipolar disorder. Transl Psychiatry. 2018;8(1):188.

25. Karlsson Linnér R, Mallard TT, Barr PB, et al. Multivariate analysis of 1.5 million people identifies genetic associations with traits related to self-regulation and addiction. Nat Neurosci. 2021;24(10):1367–1376.

26. van der Veen T, Tesfaye M, Yang JMK, et al. Genomic dimensions deconstruct the clinical heterogeneity of bipolar disorder. Res Sq. Published online August 26, 2026. doi:10.21203/rs.3.rs-10041361/v1

27. Ruan Y, Lin YF, Feng YCA, et al. Improving polygenic prediction in ancestrally diverse populations. Nat Genet. 2022;54(5):573–580.

28. Choi SW, Mak TSH, O’Reilly PF. Tutorial: a guide to performing polygenic risk score analyses. Nat Protoc. 2020;15(9):2759–2772.

