## Supplementary Figures and Methods for "MultiPGS Prediction of Bipolar Disorder Diagnosis and Clinically Relevant Subphenotypes"

### Multi-Polygenic Score Prediction of Bipolar Disorder Diagnosis and Clinically Relevant Subphenotypes

#### eFigures

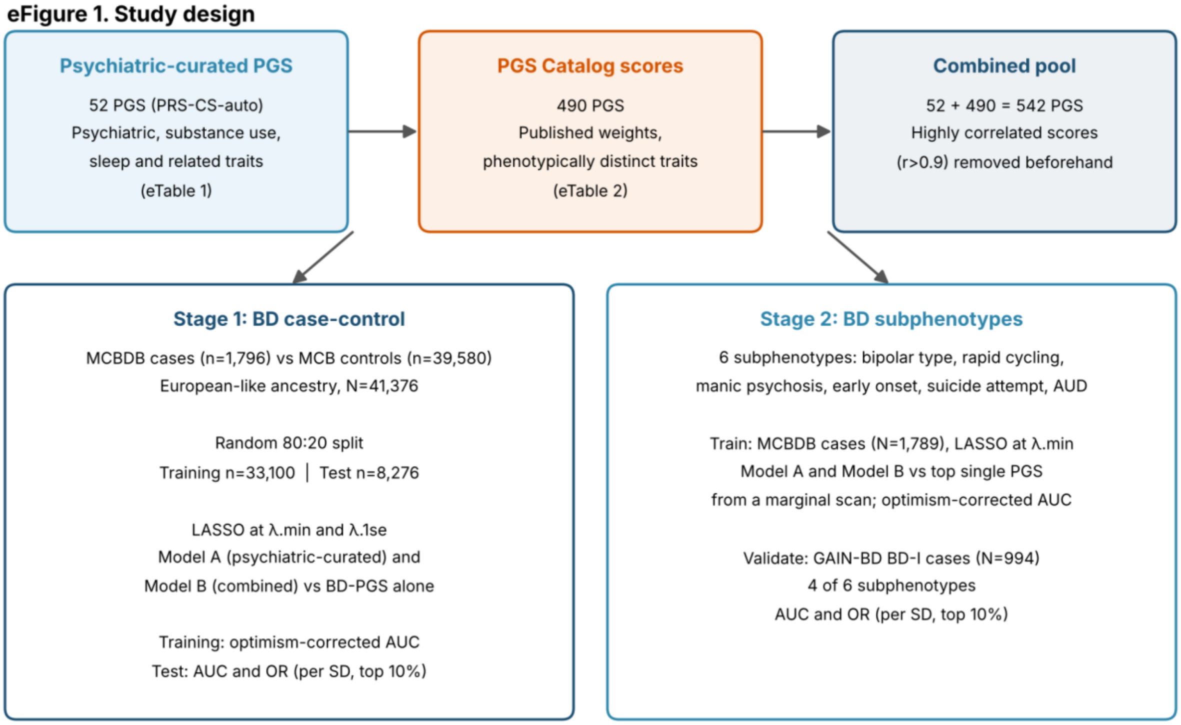


**eFigure 1. Study design.** Psychiatric-curated PGS (n=52) and PGS Catalog scores (n=490) formed a combined pool of 542 PGS. In Stage 1, multi-PGS models of BD case-control status were trained at $\lambda$.min and $\lambda$.1se in an 80% training sample and evaluated in a 20% held-out test sample, with the BD-PGS alone as the comparator. In Stage 2, models for 6 subphenotypes were trained in MCBDB cases at $\lambda$.min and compared with the top single PGS from a marginal scan. Four subphenotypes were externally validated in GAIN-BD.

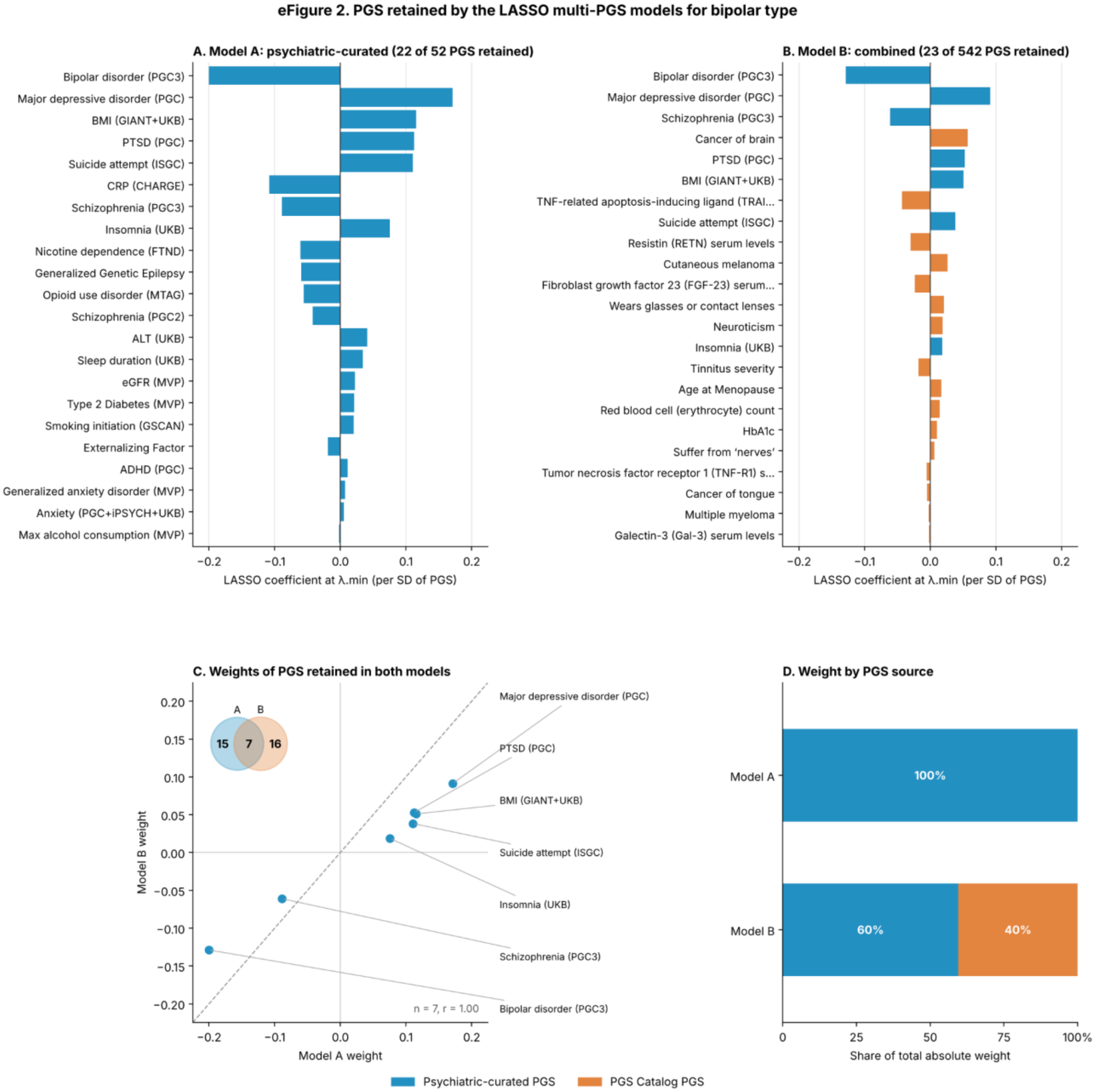



**eFigure 2. PGS retained by the LASSO multi-PGS models for bipolar type.** (A) Psychiatric-curated model (Model A) and (B) combined model (Model B), showing LASSO coefficients at $\lambda$.min per SD of PGS. (C) Weights of PGS retained in both models; the dashed line marks equal weights. The inset gives the number of PGS retained by Model A only, both models and Model B only. (D) Share of each model's total absolute weight from psychiatric-curated and PGS Catalog scores.

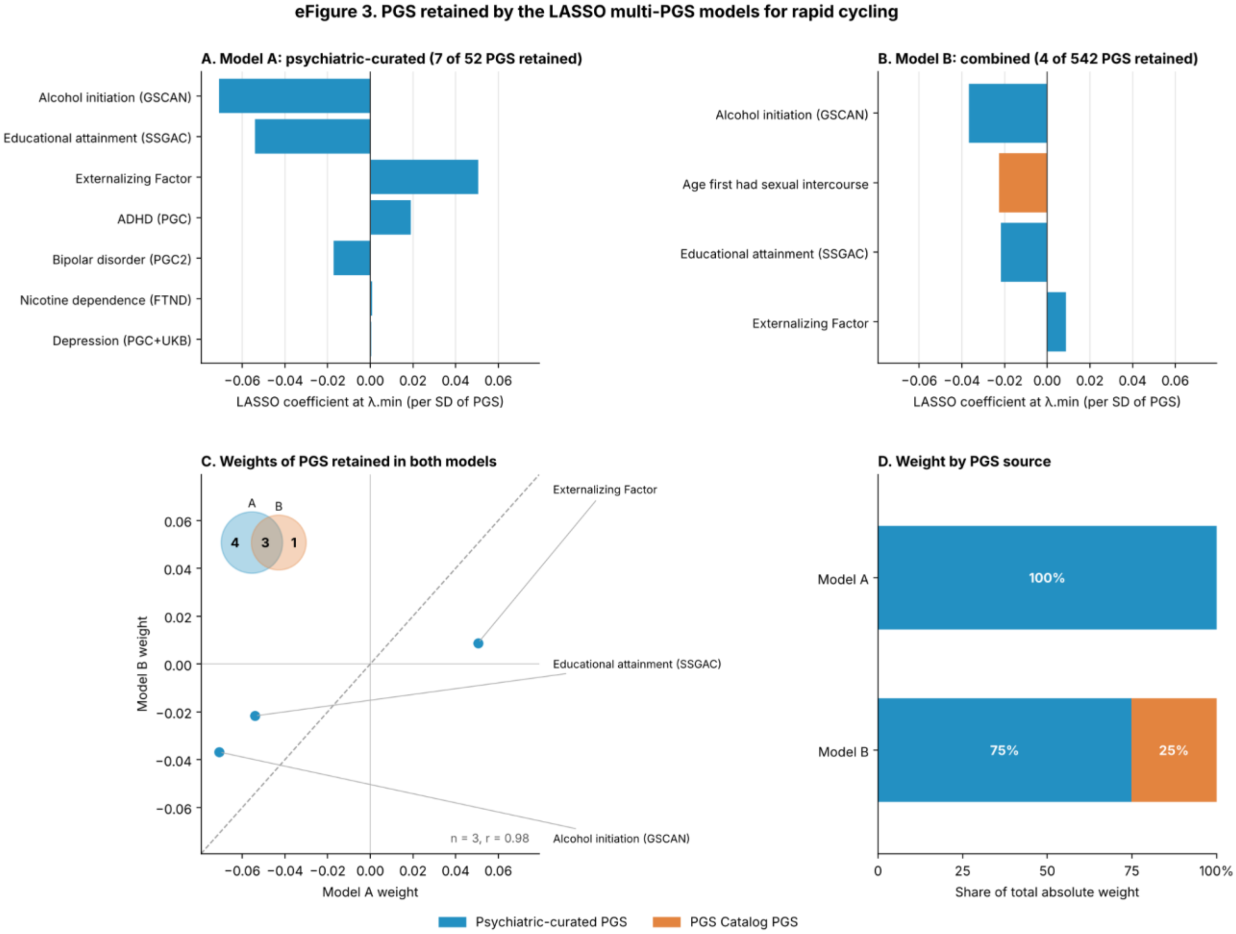


**eFigure 3. PGS retained by the LASSO multi-PGS models for rapid cycling.** (A) Psychiatric-curated model (Model A) and (B) combined model (Model B), showing LASSO coefficients at $\lambda$.min per SD of PGS. (C) Weights of PGS retained in both models; the dashed line marks equal weights. The inset gives the number of PGS retained by Model A only, both models and Model B only. (D) Share of each model's total absolute weight from psychiatric-curated and PGS Catalog scores.

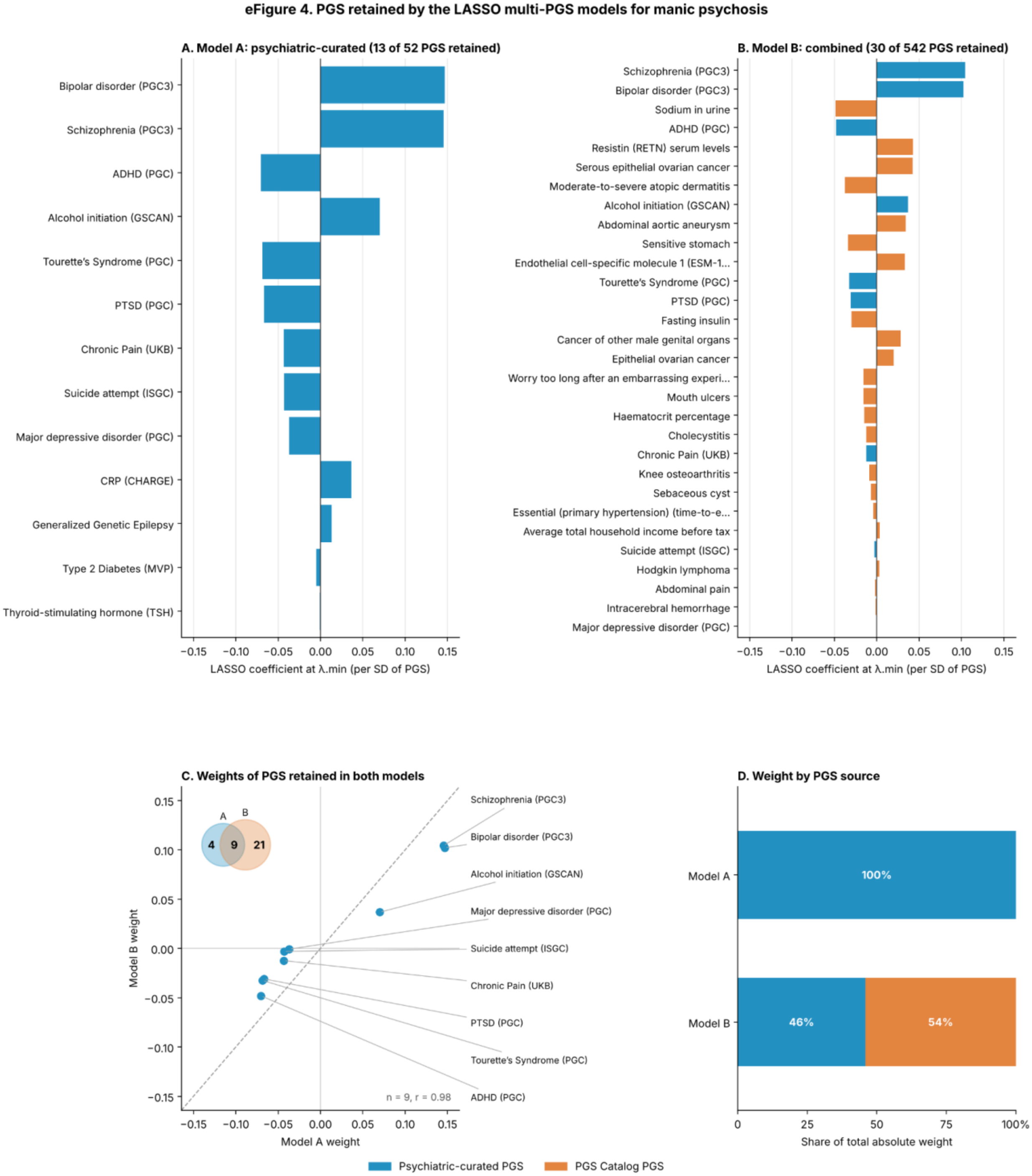



**eFigure 4. PGS retained by the LASSO multi-PGS models for manic psychosis.** (A) Psychiatric-curated model (Model A) and (B) combined model (Model B), showing LASSO coefficients at $\lambda$.min per SD of PGS. (C) Weights of PGS retained in both models; the dashed line marks equal weights. The inset gives the number of PGS retained by Model A only, both models and Model B only. (D) Share of each model's total absolute weight from psychiatric-curated and PGS Catalog scores.

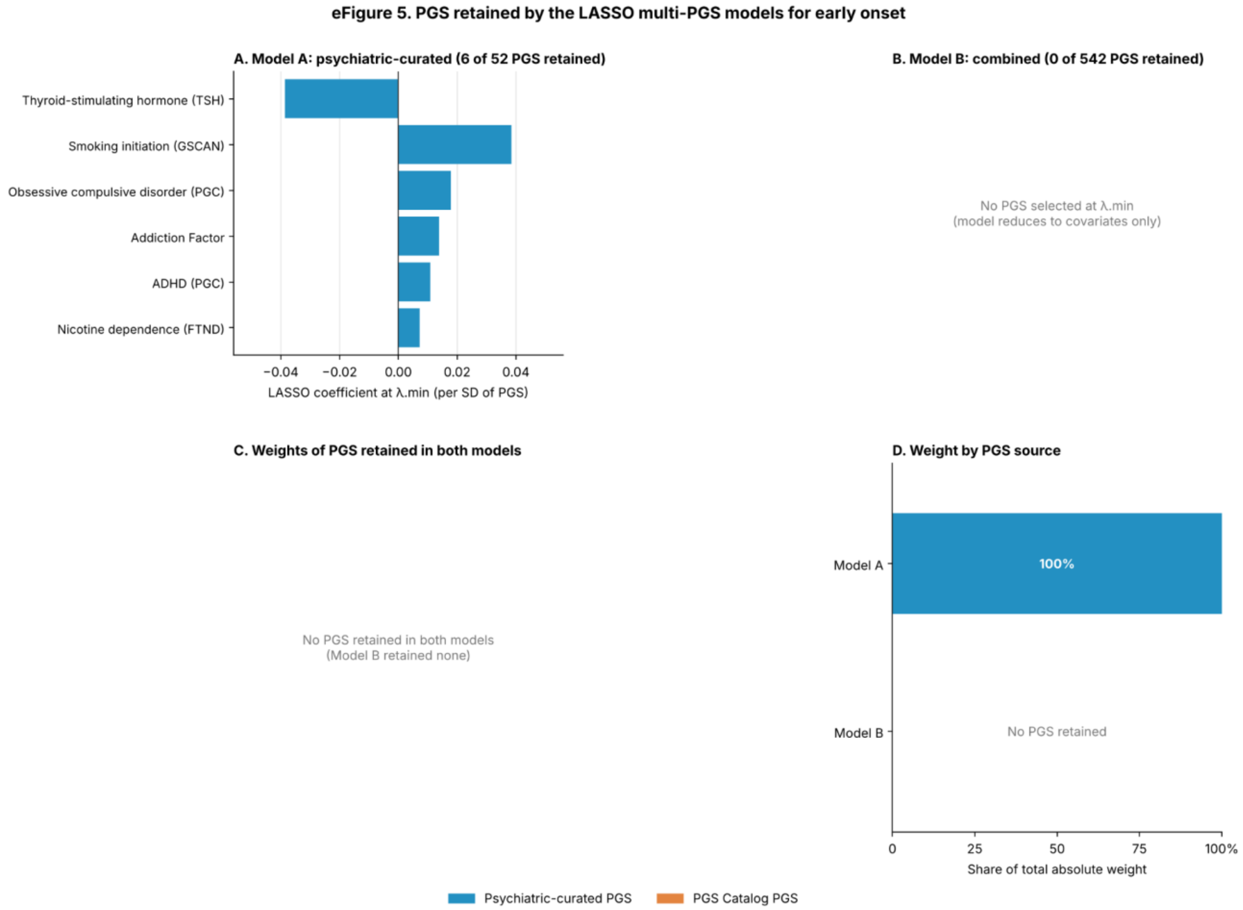


**eFigure 5. PGS retained by the LASSO multi-PGS models for early onset.** (A) Psychiatric-curated model (Model A) and (B) combined model (Model B), showing LASSO coefficients at $\lambda$.min per SD of PGS. The combined model retained no PGS, so no PGS were shared between models (C), and all of Model A's weight came from psychiatric-curated scores (D).

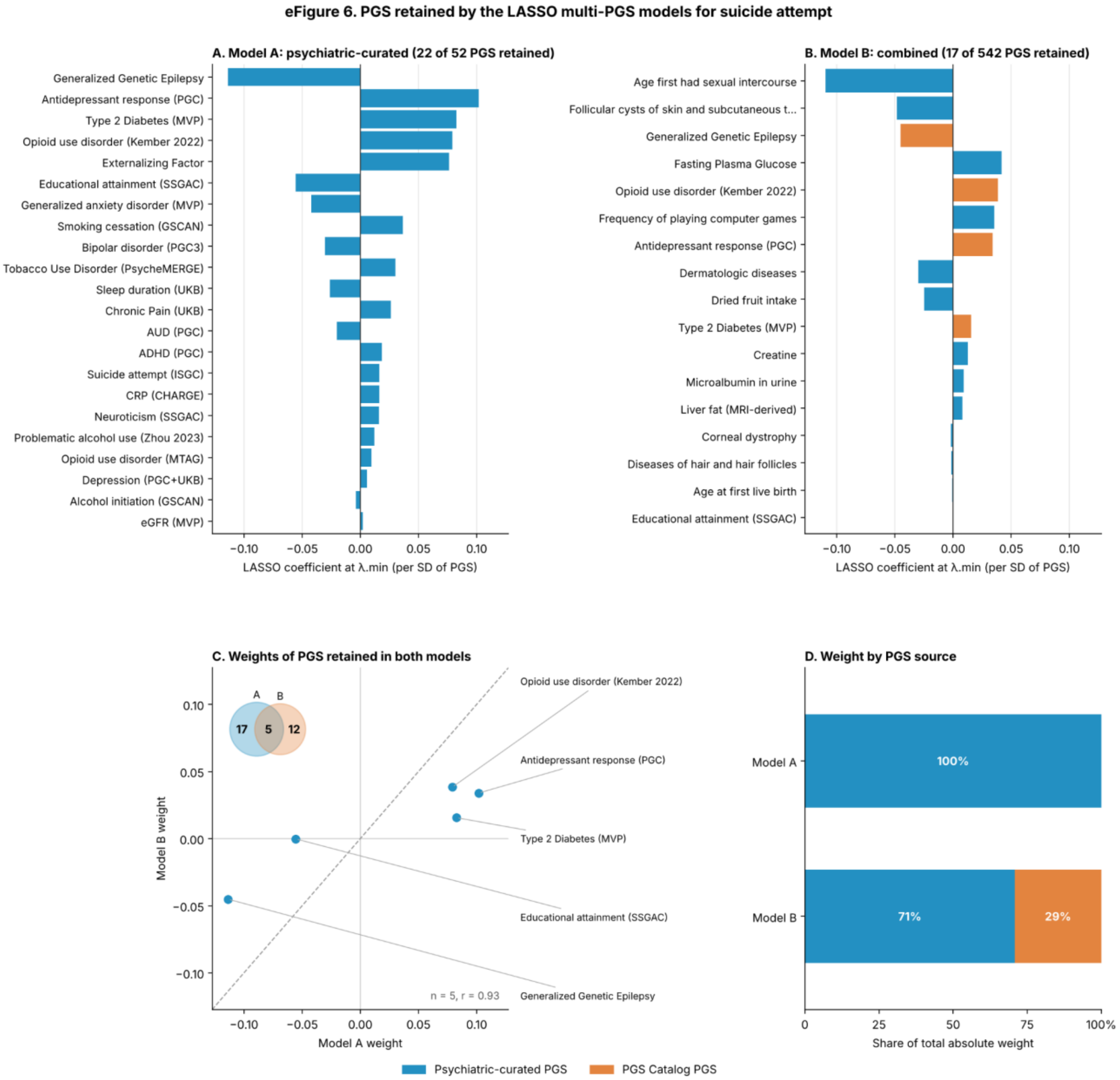


**eFigure 6. PGS retained by the LASSO multi-PGS models for suicide attempt.** (A) Psychiatric-curated model (Model A) and (B) combined model (Model B), showing LASSO coefficients at $\lambda$.min per SD of PGS. (C) Weights of PGS retained in both models; the dashed line marks equal weights. The inset gives the number of PGS retained by Model A only, both models and Model B only. (D) Share of each model's total absolute weight from psychiatric-curated and PGS Catalog scores.

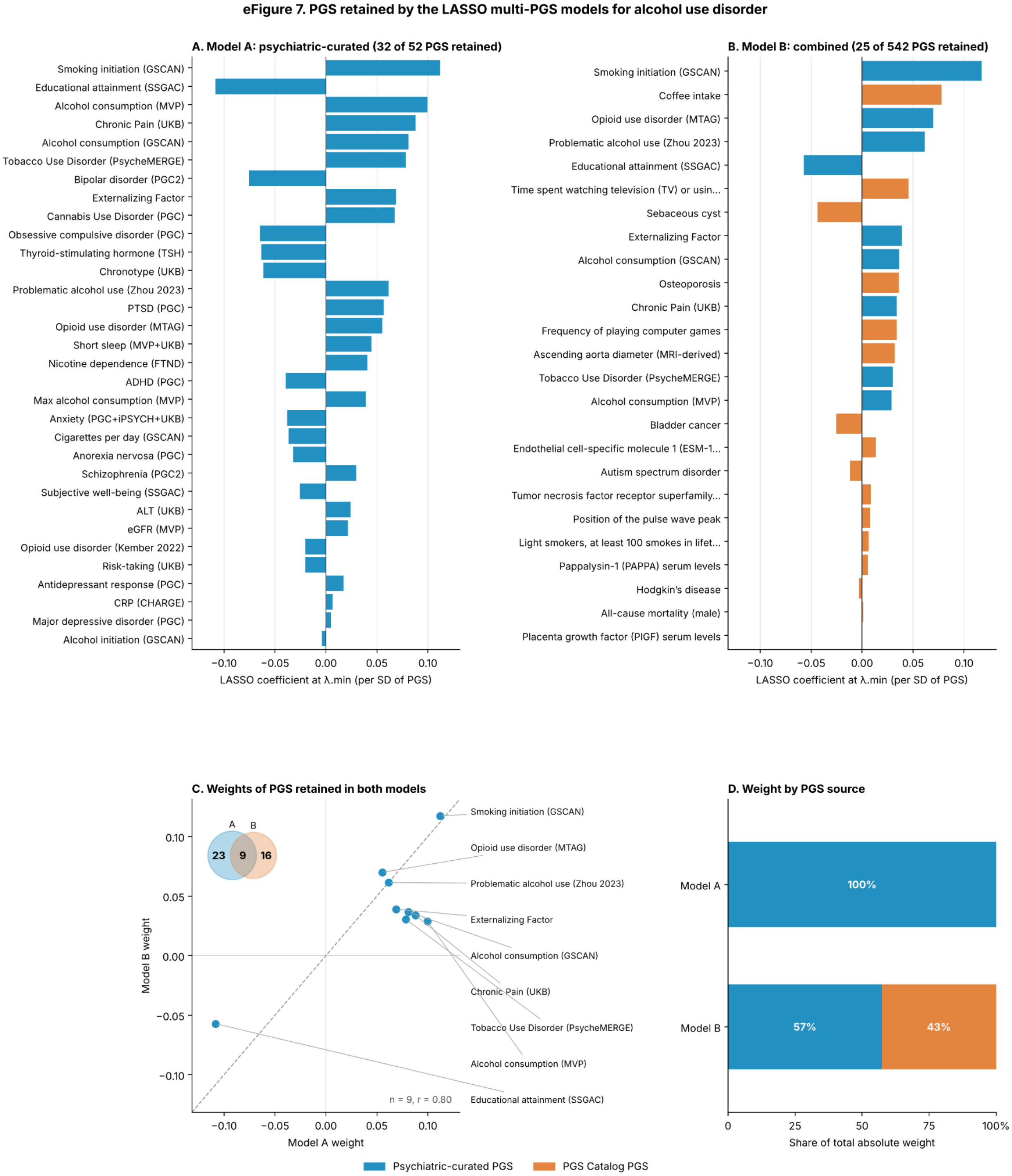



**eFigure 7. PGS retained by the LASSO multi-PGS models for alcohol use disorder (AUD).** (A) Psychiatric-curated model (Model A) and (B) combined model (Model B), showing LASSO coefficients at λ.min per SD of PGS. (C) Weights of PGS retained in both models; the dashed line marks equal weights. The inset gives the number of PGS retained by Model A only, both models and Model B only. (D) Share of each model's total absolute weight from psychiatric-curated and PGS Catalog scores.
